# PREVALENCE AND RISK FACTORS OF PRETERM BIRTHS AT BANADIR HOSPITAL IN MOGADISHU-SOMALIA: A CROSS-SECTIONAL STUDY

**DOI:** 10.64898/2026.12.29.26371663

**Authors:** Mohamed Yousef Hussien, Grace Irimu, Florence Murila

## Abstract

**Background:** Preterm birth is a major contributor to neonatal morbidity and mortality. Somalia has a high neonatal mortality burden, but primary evidence on preterm-birth prevalence and associated risk factors is limited. This study determined the prevalence of preterm birth and associated factors at Banadir Hospital in Mogadishu.

**Methods:** A hospital-based cross-sectional study was conducted from 21 August to 18 September 2022. Consecutive sampling was used to recruit 260 mother-baby dyads with live births. Gestational age was assessed using the last menstrual period and New Ballard Score. Preterm birth was defined as birth before 37 completed weeks. Prevalence was estimated with a 95% confidence interval. Bivariable and multivariable logistic regression were used to assess associated factors, with statistical significance evaluated at p<0.05.

**Results:** 27 of 260 births were preterm, giving a prevalence of 10.4% (95% CI 7.0%-14.8%). Of the preterm births, 21 (77.8%) were moderate-to-late preterm and 6 (22.2%) were very preterm. In multivariable analysis, family size below four members compared with more than seven members (AOR 0.06, 95% CI 0.01-0.39), husband cigarette smoking (AOR 6.01, 95% CI 1.56-23.13), hypertensive disorders of pregnancy (AOR 8.70,) and multiple pregnancy (AOR 5.02, 95% CI 2.13-19.19) were significantly associated with preterm birth. Cooking with charcoal or firewood in a separate kitchen rather than the living room was associated with lower odds (AOR 0.17, 95% CI 0.06-0.50).

**Conclusion:** Approximately one in ten births in this hospital sample was preterm. The findings support strengthened antenatal detection and management of hypertensive disorder, and reduction of household tobacco and cooking-smoke exposure

## Introduction

Preterm birth, defined as birth before 37 completed weeks of gestation, remains a major global maternal and newborn health challenge. Approximately 15 million babies are born preterm each year, equivalent to about one in ten births, and reported national rates have ranged from about 5% to 18% (1,2). The burden is unequally distributed: Africa and South Asia account for a large share of the global total, and estimates are higher in low-income than in high-income settings (3,4).

Prevalence varies across regions and study settings. Published estimates cited in the original study included 10.8% in Thailand, 15% in an Indian systematic review, 9.2% in Iran, 11.5% in Brazil, 7.8% in Italy and 6.7% in Spain (5-8). Differences in population risk, referral patterns, definitions, gestational-age ascertainment, and access to antenatal care limit direct comparison.

Africa carries a particularly high burden. A systematic review in Ethiopia estimated a pooled prevalence of 10.48%, while hospital-based estimates included 18.3% at Kenyatta National Hospital in Kenya, 18.6% in Kakamega, 7.7% for spontaneous preterm birth in Zambia, 16.9% in south-eastern Nigeria and 14.2% in Tanzania (9-13). These findings illustrate both the scale of the problem and the heterogeneity between African settings.

Preterm birth may occur spontaneously, follow preterm rupture of membranes, or be provider-initiated for maternal or fetal indications. Reported associated factors include hypertensive disorders of pregnancy, multiple gestation, antepartum haemorrhage, previous preterm birth, infection, short inter-pregnancy interval, inadequate antenatal care, maternal nutritional status, second-hand tobacco smoke, and household air pollution (9,10,13). Preterm infants also face increased risks of respiratory, gastrointestinal, neurological, sensory, and developmental morbidity (14).

In Somalia, prematurity has been identified as an important contributor to neonatal mortality, while primary national evidence on prevalence and associated factors remains scarce. A modelled estimate placed Somalia’s preterm-birth rate at 12% in 2010, but the prolonged disruption of the health system and limited local research leave a major evidence gap (15). This study therefore aimed to determine the prevalence of preterm birth and the risk factors associated with preterm birth among deliveries at Banadir Hospital in Mogadishu.

## Methods

### Study design and setting

A hospital-based cross-sectional study was conducted at Banadir Hospital in Wadajir District, Mogadishu, Somalia, from 21 August to 18 September 2022. Banadir Hospital is a national referral and teaching hospital providing maternity, paediatric, laboratory, antenatal, delivery, postnatal and newborn services. The maternity service recorded 600-700 deliveries per month during the study period.

### Study population

The target population was mothers who delivered live newborns at Banadir Hospital during the study period and their newborns.

### Inclusion criteria

All mothers who had a live birth at the Banadir Hospital maternity unit during the study period, together with their newborns, were eligible for recruitment.

### Exclusion criteria

Mothers who declined consent and mothers who delivered outside Banadir Hospital were excluded.

### Sample-size calculation

The sample size was calculated using the single population proportion formula:

➢ **n = Z^2^p (1 − p) / d^2^** where n was the required sample size; Z was 1.96 for a 95% confidence level; p was the estimated preterm-birth prevalence of 12.3% (0.123) reported in the Somali Regional State of Ethiopia; and d was the desired precision of 4% (0.04) (16).
➢ **n = (1.96)^2^ × 0.123 × (1 − 0.123) / (0.04)^2^ = 259, rounded to 260 mother-baby dyads.**

### Sampling and recruitment

Consecutive samples were used. Eligible mothers were approached in the labor ward, postnatal wards, and newborn unit within 24 hours of delivery. Approximately 10 participants were recruited per data-collection day until the target of 260 dyads was attained.

### Data collection and measurements

A structured interviewer-administered questionnaire captured sociodemographic, household, obstetric and newborn characteristics. Additional information was obtained from clinical files and antenatal cards. Gestational age was determined using the last menstrual period and New Ballard Score. Newborns were weighed within 24 hours using a calibrated digital scale. Maternal nutritional status was assessed using MUAC, with <23 cm classified as malnutrition under the study protocol. The questionnaire was pretested on approximately 5% of the intended sample, research assistants were trained, and a random 10% sample of completed records was checked each day for completeness.

### Variables and statistical analysis

The outcome was preterm birth, defined as a live birth from 24 weeks to before 37 completed weeks of gestation. Independent variables included maternal sociodemographic and household factors, previous and index pregnancy characteristics, and newborn characteristics. Data were analysed in Stata version 14. Frequencies and percentages described categorical variables; means with standard deviations or medians with interquartile ranges described continuous variables, as appropriate. Prevalence was calculated with a 95% confidence interval. Logistic regression was used for bivariable analyses. Variables with p<0.05 in bivariable analysis were entered into the multivariable model. CORs, AORs, 95% confidence intervals and p values are reported.

### Ethics

Ethical approval was obtained from the Kenyatta National Hospital-University of Nairobi Ethics and Research Committee (KNH-UoN ERC; protocol P133/02/2022). Permission was obtained from the Somalia Ministry of Health and Banadir Hospital administration. Written informed consent was obtained before participation. For participants younger than 18 years, written informed consent was obtained from a parent or guardian, together with participant assent in accordance with the ethics-approved procedure. Study serial numbers were used instead of participant names, and electronic and physical records were protected by password-controlled and locked storage.

## Results

### Participant recruitment

A total of 262 mothers were screened. One declined consent and one had delivered outside Banadir Hospital as in figure 1; 260 mothers and their newborns were included in the analysis. Of the 260 pregnancies, 254 (97.7%) were singleton and 6 (2.3%) were multiple pregnancies.

**Figure 1:**
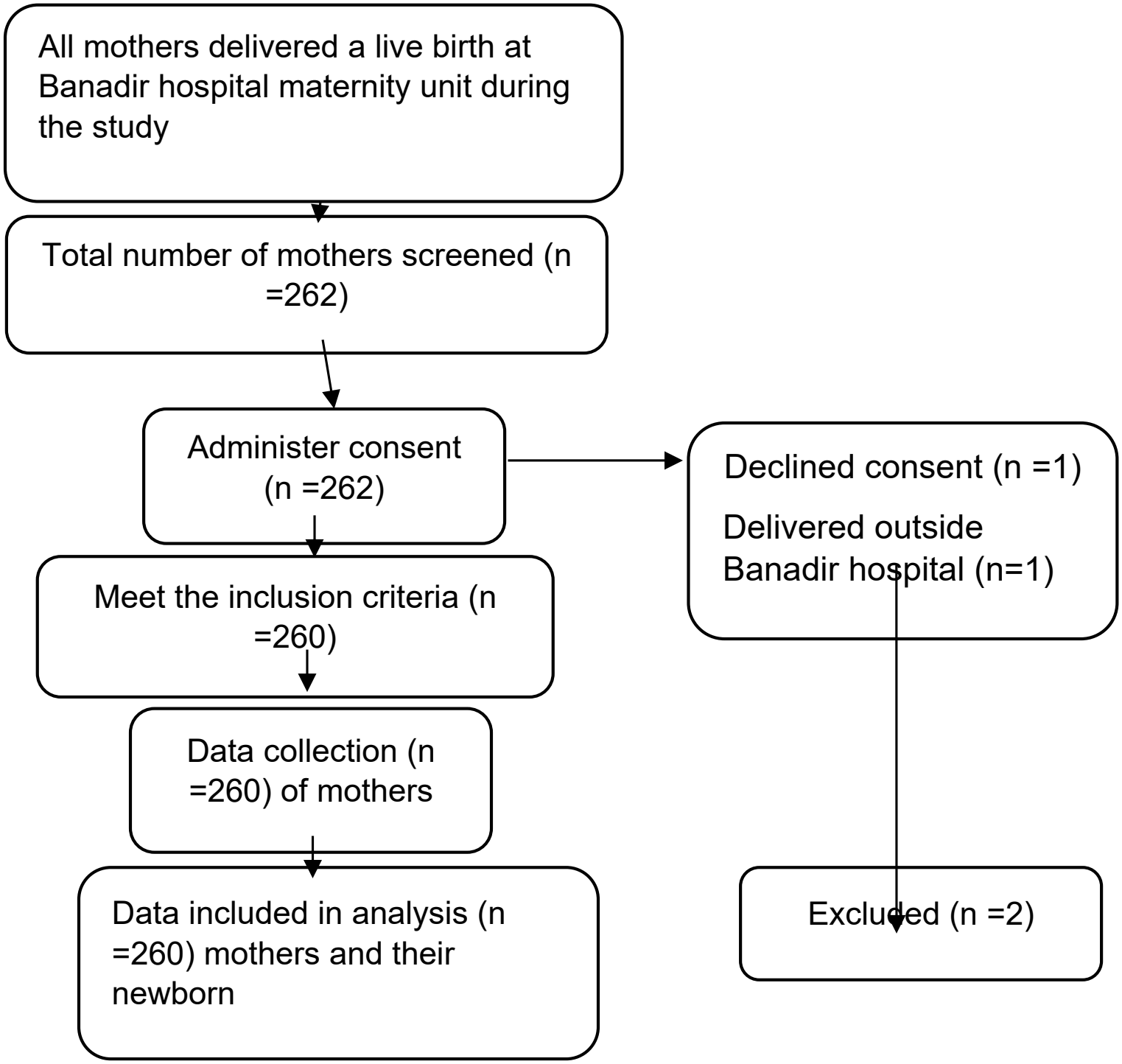
Flow chart showing recruitment process for study participants

### Sociodemographic and household characteristics

**Table 1.** Sociodemographic and household characteristics of participants (N=260)

| **Characteristic** | **n** | **%** |
|---|---|---|
| **Age, mean (SD), years** | 26.1 (6.6) | - |
| **15-18 years** | 42 | 16.2 |
| **19-35 years** | 192 | 73.8 |
| **35-42 years** | 26 | 10.0 |
| **Married** | 244 | 93.8 |
| **Unable to read and write** | 235 | 90.4 |
| **Housewife** | 209 | 80.4 |
| **Family size <4** | 63 | 24.2 |
| **Family size 4-7** | 122 | 46.9 |
| **Family size >7** | 75 | 28.8 |
| **Monthly income USD 101-200** | 174 | 66.9 |
| **IDP camp residence** | 12 | 4.6 |
| **Charcoal cooking fuel** | 230 | 88.5 |
| **Firewood cooking fuel** | 22 | 8.5 |
| **Cooking in separate kitchen** | 221 | 85.0 |
| **Cooking in living room** | 39 | 15.0 |
| **Husband smoked cigarettes** | 31 | 11.9 |
| **Among smoking husbands, smoked inside home** | 19 | 61.3 |

### Previous and index pregnancy characteristics

**Table 2.**
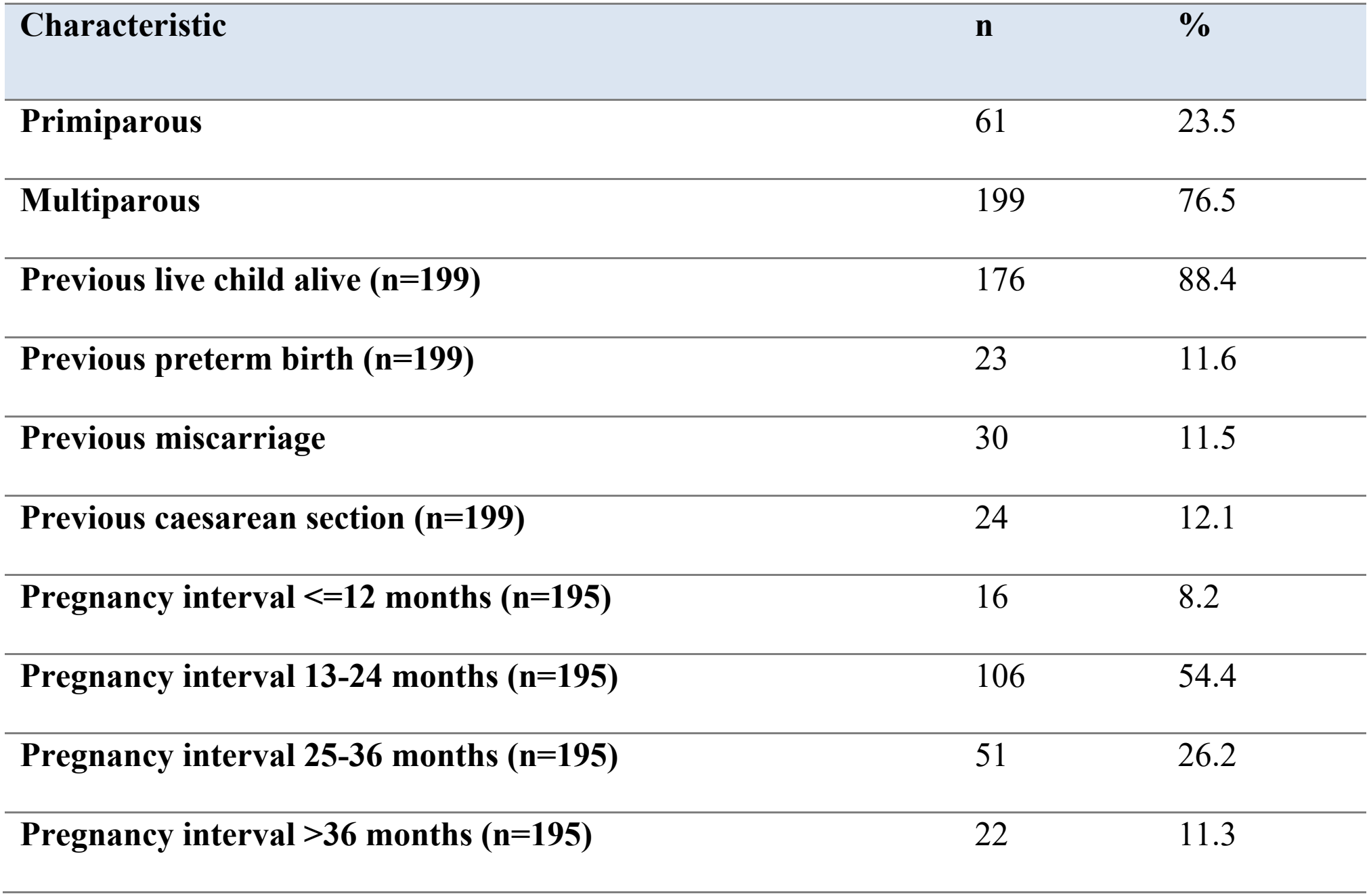
Previous pregnancy characteristics.

| **Characteristic** | **n** | **%** |
|---|---|---|
| **Primiparous** | 61 | 23.5 |
| **Multiparous** | 199 | 76.5 |
| **Previous live child alive (n=199)** | 176 | 88.4 |
| **Previous preterm birth (n=199)** | 23 | 11.6 |
| **Previous miscarriage** | 30 | 11.5 |
| **Previous caesarean section (n=199)** | 24 | 12.1 |
| **Pregnancy interval <=12 months (n=195)** | 16 | 8.2 |
| **Pregnancy interval 13-24 months (n=195)** | 106 | 54.4 |
| **Pregnancy interval 25-36 months (n=195)** | 51 | 26.2 |
| **Pregnancy interval >36 months (n=195)** | 22 | 11.3 |

**Table 3.** Index pregnancy and antenatal-care characteristics (N=260 unless otherwise stated)

| **Characteristic** | **n** | **%** |
|---|---|---|
| **Hypertensive disorder of pregnancy** | 11 | 4.2 |
| **Antepartum haemorrhage** | 13 | 5.0 |
| **Self-reported UTI symptoms** | 120 | 46.2 |
| **Malaria infection** | 20 | 7.7 |
| **History of PROM** | 30 | 11.5 |
| **Multiple pregnancy** | 6 | 2.3 |
| **Pregnancy planned** | 194 | 74.6 |
| **Any ANC attendance** | 250 | 96.2 |
| **One ANC visit (n=250)** | 40 | 16.0 |
| **Two ANC visits (n=250)** | 188 | 75.3 |
| **Three ANC visits (n=250)** | 17 | 6.8 |
| **Four or more ANC visits (n=250)** | 5 | 1.9 |
| **Iron-folic acid supplement** | 221 | 85.0 |
| **Haemoglobin <10 g/dL** | 119 | 45.8 |
| **Spontaneous vaginal delivery** | 241 | 92.7 |
| **Stress during pregnancy** | 79 | 30.4 |
| **Oligohydramnios** | 11 | 4.2 |

Although 250/260 (96.2%) participants had at least one ANC contact, only 5/250 (1.9%) reported four or more contacts; 228/250 (91.2%) reported one or two contacts. Thus, high attendance did not indicate adequate frequency of antenatal contacts.

### Prevalence and characteristics of preterm birth

Twenty-seven of 260 births were preterm, corresponding to a prevalence of 10.4% (95% CI 7.0%-14.8%). Mean gestational age among preterm births was 33.8 weeks (SD 2.4; range 30-36). Twenty-one (77.8%) were moderate-to-late preterm and six (22.2%) were very preterm; no extreme preterm births were observed. Of the preterm newborns, 18/27 (66.7%) were male. Seventeen (63.0%) weighed 1500-2499 g, six (22.2%) weighed 1000-1499 g and four (14.8%) weighed at least 2500 g.

### Factors associated with preterm birth

Bivariable analyses examined sociodemographic, household, previous pregnancy, index pregnancy, and newborn variables. Factors meeting the study criterion for multivariable analysis were family size, husband cigarette smoking, location of cooking with charcoal or firewood, HDP, APH, multiple pregnancy and oligohydramnios. Previous pregnancy characteristics and newborn sex were not statistically significant in the reported bivariable analyses.

**Table 4.** Multivariable logistic regression of factors associated with preterm birth.

| **Factor** | **AOR (95% CI)** | **p value** |
|---|---|---|
| **Family size <4 vs >7** | 0.06 (0.01-0.39) | 0.003 |
| **Family size 4-7 vs >7** | 0.28 (0.05-1.48) | 0.134 |
| **Husband smokes cigarettes** | 6.01 (1.56-23.13) | 0.009 |
| **Cooking in kitchen vs living room** | 0.17 (0.06-0.50) | 0.001 |
| **HDP present** | 8.70 (1.83-41.36) | 0.007 |
| **APH present** | 4.88 (0.86-27.70) | 0.073 |
| **Multiple vs singleton pregnancy** | 5.02 (2.13-19.19) | <0.001 |
| **Oligohydramnios present** | 3.87 (0.74-20.32) | 0.109 |

Variables that met the bivariable criterion were entered into the multivariable model. After adjustment, family size below four members, husband cigarette smoking, cooking in a separate kitchen, hypertensive disorders of pregnancy and multiple pregnancy remained statistically significant, while family size of four to seven members, antepartum haemorrhage and oligohydramnios were not statistically significant.

## Discussion

This study found a preterm-birth prevalence of 10.4% at Banadir Hospital. The prevalence was accompanied by strong associations with husband cigarette smoking, hypertensive disorders of pregnancy and multiple pregnancy. Cooking with charcoal or firewood in a separate kitchen rather than the living room was inversely associated with preterm birth. The findings provide important primary evidence from Somalia, where published facility-based data have been limited.

The observed prevalence was close to the estimated global rate of approximately 11% and to findings from the Somali Region of Ethiopia (12.3%), the Amhara Region of Ethiopia (11.4%), the Ethiopian pooled estimate (10.48%), Thailand (10.8%) and Brazil (11.5%) (2,5,6,9,16). This broad similarity suggests that the Banadir estimate is plausible within the range reported in comparable settings, although hospital-based estimates should not be treated as national population prevalence.

The prevalence was lower than hospital-based estimates reported from Kenyatta National Hospital in Kenya (18.3%), Kakamega in Kenya (18.6%), south-eastern Nigeria (16.9%), Ghana (14.1%), and Tanzania (14.2%) (10,12,13). It was higher than estimates from some better-resourced or differently sampled settings, including Italy (7.8%), Spain (6.7%), Bhutan (6.4%), and spontaneous preterm birth in Zambia (7.7%) (7,8,11). Differences may reflect referral patterns, case mix, study duration, definitions, inclusion of spontaneous and provider-initiated preterm birth, gestational-age methods, and access to antenatal services.

Moderate-to-late preterm births accounted for 77.8% of preterm births, while 22.2% were very preterm and none were extreme preterm. The predominance of later preterm births is consistent with evidence that moderate and late preterm births comprise the largest share of preterm deliveries globally. The absence of extreme preterm births may reflect their lower frequency, the short recruitment period, births occurring before hospital arrival, or early deaths before postnatal assessment; these explanations remain hypotheses rather than measured findings.

Husband cigarette smoking was associated with sixfold higher adjusted odds of preterm birth. This aligns with evidence linking second-hand tobacco smoke during pregnancy with preterm delivery, including studies from Iran and Vietnam (17,18). A biologically plausible pathway involves nicotine-related vasoconstriction, carbon monoxide exposure, impaired placental oxygen transfer, inflammation, and oxidative stress. Because exposure was self-reported and the number of exposed participants was limited, the effect estimate should nevertheless be interpreted cautiously.

Cooking in a separate kitchen was associated with lower odds of preterm birth than cooking in the living room. This finding is consistent with studies linking household air pollution and use of biomass or solid fuels with adverse birth outcomes in Ghana, China, and Nigeria (19-21). The result reflects differences in proximity and ventilation rather than proof that a separate kitchen eliminates exposure. The study did not measure particulate matter, carbon monoxide, room ventilation, or duration of exposure.

Hypertensive disorders of pregnancy were associated with markedly increased odds of preterm birth. Similar associations have been reported in Kenya, Ethiopia, Italy, and Iran (7,9,10,22). Placental vascular dysfunction, maternal clinical deterioration, and the need for medically indicated early delivery are plausible explanations. This finding reinforces the importance of timely blood-pressure screening, early recognition of pre-eclampsia and appropriate referral and delivery planning.

Multiple pregnancy was also associated with preterm birth, consistent with evidence from Tanzania and global epidemiological studies (13,23). Uterine overdistension and the greater frequency of pregnancy complications contribute to the elevated risk. Multiple pregnancies cannot always be prevented, but early identification can support closer surveillance, counselling, and facility-based delivery planning.

Any ANC attendance was common, but the frequency of care was low: 91.2% of ANC attendees reported only one or two contacts and only 1.9% reported four or more. Reporting attendance alone would therefore overstate the adequacy of care. Although ANC frequency was not statistically significant in the reported bivariable analysis, the distribution remains programmatically important because antenatal contacts provide opportunities to detect hypertension, anemia, multiple pregnancy, and other complications.

Family size below four members was inversely associated with preterm birth when compared with households of more than seven members. Similar findings have been reported in Ethiopian hospital studies. Explanations include differences in household resources, caregiving burden, and access to care, but these mechanisms were not directly measured. The direction and magnitude of the association should be interpreted cautiously, particularly because the adjusted estimates had wide confidence intervals.

Newborn sex was not significantly associated with preterm birth in this study. This is consistent with some Kenyan and UK findings but differs from large cohort evidence reporting modestly higher preterm-birth risk among male fetuses. The present study may have had limited power to detect a modest association because only 27 preterm events occurred.

### Strengths and limitations

The study contributes rare primary evidence from Somalia, used consecutive recruitment, and applied both LMP and New Ballard assessment. However, it was conducted in one referral hospital over approximately one month, limiting generalisability and the ability to assess seasonal variation. The cross-sectional design supports association, not causation. Some exposures, including UTI symptoms and household smoke, were self-reported. Gestational age was appropriately assessed postnatally using LMP and New Ballard Score in this study context; early-pregnancy ultrasound can provide more precise antenatal dating, but lack of routine ultrasound should be considered alongside the study’s postnatal design rather than treated as the principal limitation. Several estimates had wide confidence intervals because exposure groups and the number of preterm events were small.

## Conclusion

Preterm birth affected 10.4% of live births enrolled at Banadir Hospital. Husband cigarette smoking, hypertensive disorders of pregnancy and multiple pregnancy were associated with increased odds, while cooking with charcoal or firewood in a separate kitchen was associated with reduced odds compared with cooking in the living room. High ANC attendance masked a small number of contacts for most participants. Strengthening early and repeated antenatal contact, blood-pressure surveillance, management of hypertensive disorders, monitoring of multiple pregnancies and reduction of household smoke exposure may help address the burden. Larger multicentre and longer-duration studies are needed to generate more representative estimates for Somalia.

## Data Availability

All data produced in the present study are available upon reasonable request to the author

## Declarations

### Ethics approval and consent to participate

The study was approved by the Kenyatta National Hospital-University of Nairobi Ethics and Research Committee (KNH-UoN ERC; P133/02/2022). Permission was obtained from Banadir Hospital and the Somalia Ministry of Health. Written informed consent was obtained before participation. For participants younger than 18 years, written informed consent was obtained from a parent or guardian, together with participant assent in accordance with the ethics-approved procedure.

### Consent for publication

Not applicable. No identifiable individual participant information is reported.

### Availability of data and materials

De-identified data may be available from the corresponding author on reasonable request and subject to the original ethics approval and applicable confidentiality requirements.

### Contributions

MYH conceived and designed the study, supervised data collection, contributed to analysis and interpretation, and drafted the original dissertation and manuscript. GI and FM provided academic and clinical supervision, contributed to study design and interpretation, reviewed and approved the work.

## List of abbreviations

Abbreviation: Meaning
ANC: antenatal care
AOR: adjusted odds ratio
APH: antepartum haemorrhage
CI: confidence interval
COR: crude odds ratio
CS: caesarean section
HDP: hypertensive disorders of pregnancy
IDP: internally displaced person
IQR: interquartile range
LMP: last menstrual period
MUAC: mid-upper arm circumference
PROM: premature rupture of membranes
SD: standard deviation
SVD: spontaneous vaginal delivery
UTI: urinary tract infection
WHO: World Health Organization

## Acknowledgements

Thanks are due to Allah for making the work possible. I am deeply indebted to my mentor and supervisor, Prof. Grace Irimu and Dr. Florence Murilla, for their invaluable guidance and support. Acknowledgement is extended to the Ministry of Health of Somalia and the Banadir Hospital Administration, particularly the Department of Research and Ethics, for authorising and facilitating the study.

## References

1. World Health Organization. Preterm birth [Internet]. Geneva: World Health Organization; 2022 [cited 2026 Nov 20]. Available from: https://www.who.int/news-room/fact-sheets/detail/preterm-birth

2. Walani SR. Global burden of preterm birth. Int J Gynaecol Obstet. 2020;150(1):31–3.

3. Blencowe H, Cousens S, Chou D, Oestergaard M, Say L, Moller AB, et al. Born Too Soon: the global epidemiology of 15 million preterm births. Reprod Health. 2013;10(Suppl 1):S2. doi:10.1186/1742-4755-10-S1-S2.

4. Chawanpaiboon S, Vogel JP, Moller AB, Lumbiganon P, Petzold M, Hogan D, et al. Global, regional, and national estimates of levels of preterm birth in 2014. Lancet Glob Health. 2019;7(1):e37–46.

5. Vakilian K, Ranjbaran M, Khorsandi M, Sharafkhani N, Khodadost M. Prevalence of preterm labor in Iran: a systematic review and meta-analysis. Iran J Reprod Med. 2015;13(12):743–8.

6. Do Carmo Leal M, Esteves-Pereira AP, Nakamura-Pereira M, Torres JA, Theme-Filha M, Domingues RMSM, et al. Prevalence and risk factors related to preterm birth in Brazil. Reprod Health. 2016;13(Suppl 3):127.

7. Granese R, Gitto E, D’Angelo G, Falsaperla R, Corsello G, Amadore D, et al. Preterm birth: seven-year retrospective study in a single centre population. Ital J Pediatr. 2019;45:45. doi:10.1186/s13052-019-0643-9.

8. Hidalgo-Lopezosa P, Jimenez-Ruz A, Carmona-Torres JM, Hidalgo-Maestre M, Rodriguez-Borrego MA, Lopez-Soto PJ. Sociodemographic factors associated with preterm birth and low birth weight. Women Birth. 2019;32(6):e538–43.

9. Muchie KF, Lakew AM, Teshome DF, Yenit MK, Sisay MM, Mekonnen FA, et al. Epidemiology of preterm birth in Ethiopia: systematic review and meta-analysis. BMC Pregnancy Childbirth. 2020;20.

10. Wagura P, Wasunna A, Laving A, Wamalwa D, Ng’ang’a P. Prevalence and factors associated with preterm birth at Kenyatta National Hospital. BMC Pregnancy Childbirth. 2018;18:107. doi:10.1186/s12884-018-1740-2.

11. Mwansa K, Ahmed Y, Vwalika B. Prevalence and factors associated with spontaneous preterm birth at University Teaching Hospital, Lusaka, Zambia. Med J Zambia. 2020;47(1):48–56.

12. Iyoke CA, Lawani OL, Ezugwu EC, Ilechukwu G, Nkwo PO, Mba SG, et al. Prevalence and perinatal mortality associated with preterm births in a tertiary medical center in Southeast Nigeria. Int J Womens Health. 2014;6:881–8.

13. Temu TB, Masenga G, Obure J, Mosha D, Mahande MJ. Maternal and obstetric risk factors associated with preterm delivery at a referral hospital in northern-eastern Tanzania. Asian Pac J Reprod. 2016;5(5):365–70.

14. Behrman RE, Butler AS, editors. Preterm birth: causes, consequences, and prevention. Washington (DC): National Academies Press; 2007. doi:10.17226/11622.

15. Blencowe H, Cousens S, Oestergaard MZ, Chou D, Moller AB, Narwal R, et al. National, regional, and worldwide estimates of preterm birth rates in 2010 with time trends since 1990. Lancet. 2012;379(9832):2162–72.

16. Muhumed II, Kebira JY, Mabalhin MO. Preterm birth and associated factors among mothers who gave birth in Fafen Zone public hospitals, Somali Regional State, Eastern Ethiopia. Res Rep Neonatol. 2021;11:23–33. doi:10.2147/RRN.S299267.

17. Mojibyan M, Karimi M, Bidaki R, Rafiee P, Zare A. Exposure to second-hand smoke during pregnancy and preterm delivery. Int J High Risk Behav Addict. 2013;1(4):149–53.

18. Rang NN, Hien TQ, Chanh TQ, Thuyen TK. Preterm birth and secondhand smoking during pregnancy: a case-control study from Vietnam. PLoS One. 2020;15.

19. Hussein H, Shamsipour M, Yunesian M, Hasanvand MS, Fotouhi A. Association of adverse birth outcomes with exposure to fuel type use: a prospective cohort study in northern Ghana. Heliyon. 2020;6.

20. Jiang M, Qiu J, Zhou M, He X, Cui H, Lerro C, et al. Exposure to cooking fuels and birth weight in Lanzhou, China: a birth cohort study. BMC Public Health. 2015;15.

21. Roberman J, Emeto TI, Adegboye OA. Adverse birth outcomes due to exposure to household air pollution from unclean cooking fuel among women of reproductive age in Nigeria. Int J Environ Res Public Health. 2021;18.

22. Alijahan R, Hazrati S, Mirzarahimi M, Pourfarzi F, Hadi PA. Prevalence and risk factors associated with preterm birth in Ardabil, Iran. Iran J Reprod Med. 2014;12(1):47.

23. Vogel JP, Chawanpaiboon S, Moller AB, Watananirun K, Bonet M, Lumbiganon P. The global epidemiology of preterm birth. Best Pract Res Clin Obstet Gynaecol. 2018;52:3–12.

